# Hypothermic oxygenated machine perfusion in pediatric liver transplantation: a single-center propensity score-matched analysis

**DOI:** 10.64898/2026.12.05.26369737

**Authors:** María Velayos, Lucas Moratilla-Lapeña, Javier Serradilla, Alba Sánchez-Galán, Carlos De la Torre, José Luis Encinas, Iñigo Velasco, Pilar Guillermo, María José Quiles, Esteban Frauca, Ane Miren Andrés, Francisco Hernández

## Abstract

**Background:** In adult liver transplantation, hypothermic oxygenated machine perfusion (HOPE) reduces early allograft dysfunction (EAD) and may lower graft loss, whereas pediatric evidence remains limited to small series. We compared HOPE with static cold storage (SCS) in pediatric liver transplantation.

**Methods:** single-center retrospective cohort study of 148 pediatric liver transplants (139 recipients) performed between 2018 and 2026, comprising 55 HOPE and 93 SCS procedures. HOPE preserved transplants were matched 1:1 to SCS controls using propensity scores. The primary outcome was 60-day graft loss.

**Results:** Propensity score matching yielded 50 pairs, with 45 brain-dead donors (90%) and 5 circulatory-death donors (10%) per group; reduced or split grafts accounted for 78% of HOPE and 82% of SCS transplants. Graft loss at 60 days occurred in 2 of 50 transplants (4.0%) with HOPE versus 7 of 50 (14.0%) with SCS (risk difference, −10.0 percentage points; 95% CI, −22.5 to 1.8; odds ratio, 0.29; 95% CI, 0.05–1.16). HOPE was associated with lower peak AST (1457 vs 2395 IU/L; *p = 0.007*), lower peak ALT (995 vs 1560 IU/L; *p = 0.015*), and less EAD (38% vs 62%; *p = 0.016*). Primary nonfunction (4% vs 6%), acute rejection (2% vs 14%; *p = 0.059*), hepatic artery thrombosis (6% vs 6%), and biliary complications did not differ significantly between groups.

**Conclusions:** In this propensity score-matched pediatric cohort, HOPE was associated with numerically lower 60-day graft loss, though confidence intervals remained wide. Reduced early graft injury is hypothesis-generating and warrants confirmation in larger, multicenter prospective studies

## 1. INTRODUCTION

Outcomes after pediatric liver transplantation (LT) have improved substantially over recent decades, with excellent long-term patient and graft survival. Nevertheless, waiting-list mortality persists, and access to transplantation remains particularly challenging for infants and small children because of the limited availability of size-matched organs^1–3^. Split and reduced-size grafts have broadened access to transplantation, and the selective use of grafts from donors after circulatory death (DCD) offers a further opportunity to expand the donor pool^4,5^. These grafts, together with complex recipient hepatectomies and demanding transplant logistics, make graft preservation more challenging, particularly when back-table preparation or delays before implantation prolong cold ischemia^6,7^.

Static cold storage (SCS) remains the standard method of liver preservation. Cooling reduces metabolic demand, but under ischemic conditions ATP is depleted and succinate accumulates. Upon reperfusion, rapid oxidation of accumulated succinate promotes the production of mitochondrial reactive oxygen species, contributing to hepatocellular and endothelial injury and triggering a sterile inflammatory response ^8,9^. Ischemia–reperfusion injury (IRI) can impair early graft recovery, contribute to early allograft dysfunction (EAD) and in severe injury may lead to primary nonfunction (PNF) and early graft loss ^8^. EAD is a clinically relevant measure of impaired recovery during the first postoperative week and has been associated with graft loss in pediatric recipients^10^.

Hypothermic oxygenated perfusion (HOPE) supports the recovery of mitochondrial oxidative metabolism before warm reperfusion. Oxygen delivery at low temperatures promotes ATP replenishment and gradual succinate oxidation, attenuating the burst of reactive oxygen species at reperfusion and the ensuing inflammatory response^2,6^. HOPE also allows part of the preservation interval to take place under oxygenated perfusion, which is particularly relevant when graft preparation or recipient surgery delays implantation. In adult liver transplantation, randomized trials have reported lower rates of EAD and biliary complications with HOPE, and observational cohorts have reported improved graft survival in selected settings^11–16^.

Pediatric experience with HOPE has focused largely on its feasibility in technically complex procedures, as described in case reports and small series. Direct comparisons with SCS remain limited. In a retrospective study of pediatric ex situ split grafts, HOPE was associated with less postreperfusion syndrome and less severe histological IRI, while EAD rates were similar between groups^17^. In a subsequent study of complex pediatric liver transplantation, HOPE was associated with shorter cold ischemia and similar death-censored graft survival compared with a historical SCS cohort^18^. Although pediatric studies have reported less histological injury at reperfusion or shorter cold ischemia with HOPE, whether these findings translate into better early graft function or a lower risk of early graft loss across graft types remains unclear.

The aim of this single-center study was to compare HOPE following SCS with SCS alone in pediatric liver transplantation, using propensity score (PS) matching to account for measured differences in recipient, donor, and graft characteristics. The primary outcome was graft loss within 60 days of transplantation. Secondary outcomes included early graft function, including EAD, rejection, vascular and biliary complications and patient survival.

## 2. METHODS

### 2.1. Study design and patients

This single-center retrospective study included consecutive deceased-donor liver transplants performed in pediatric recipients (<18 years of age) at a tertiary national referral center for pediatric liver transplantation between 2018 and 2026. Grafts treated with HOPE between 2024 and 2026 were compared grafts preserved by SCS alone between 2018 and 2025. In-situ split grafts, combined organ transplants and living-donor transplants were excluded. The unit of analysis was the transplant. Recipients who underwent more than one transplant during the study period, including early retransplantation after graft loss, contributed one observation per transplant, and each graft was assigned to the preservation method used for that graft.

HOPE was introduced into clinical practice at our center in February 2024. Thereafter, HOPE was applied to grafts with an anticipated total preservation time >7 hours, split or reduced-size grafts, grafts requiring complex back-table reconstruction, grafts from DCD donors, and other situations considered by the transplant team to carry increased ischemic stress. All recipients had a minimum follow-up of 3 months. This study was reported in accordance with the STROBE guidelines.

The study was conducted in accordance with the Declaration of Helsinki, the Declaration of Istanbul, and Good Clinical Practice guidelines. The study protocol was approved by the Institutional Review Board of La Paz University Hospital (protocol PI-6679). Written informed consent was waived according to the retrospective nature of the study.

### 2.2. HOPE protocol

HOPE was performed according to previously described protocols.^19–22^ Graft procurement, transport, and back-table preparation followed the institutional standards.

HOPE is performed via the portal vein at a pressure of 3-5 mmHg, achieving flow rates of 150-250 mL/min. The perfusate consisted of 3 L of Belzer MPS® UW Machine Perfusion Solution (Bridge to Life, Northbrook, IL, USA) or equivalent, continuously oxygenated using 100% oxygen at 1–2 L/min to achieve a perfusate PaO of 450–500 mmHg. The perfusion temperature was maintained between 4 and 10°C. The perfusate drained freely through the inferior vena cava and continuously recirculated. The perfusion parameters were continuously monitored.

Graft reduction, hyper-reduction, or splitting was performed during HOPE when technically feasible. Perfusion can be temporarily interrupted for specific procedural steps, including intraoperative cholangiography. Following HOPE, grafts were either implanted directly.

Cold ischemia time (CIT) was defined as the interval from the initiation of the donor cold flush to the start of hypothermic oxygenated perfusion (HOPE) in the HOPE group, and to graft removal from ice for implantation in the SCS group. HOPE duration was defined as the interval from the start to the end of machine perfusion. Implantation warm ischemia time was defined as the interval from graft removal from the perfusion device in the HOPE group or from ice in the SCS group to portal reperfusion in the recipient. Total preservation time was defined as the interval from the initiation of the donor cold flush to portal reperfusion and comprised CIT, HOPE duration where applicable, and implantation warm ischemia time.

For grafts from DCD recovered using normothermic regional perfusion (NRP), functional donor warm ischemia time (fWIT) was defined as the interval from the onset of donor hypoperfusion to the initiation of NRP. NRP duration was defined as the interval from the initiation to the cessation of regional perfusion.

### 2.3. Data collection and outcomes

Data were retrospectively collected from the institutional transplant database and electronic medical records, including recipient characteristics (age, sex, weight, underlying disease and whether the index transplant was a retransplantation), donor characteristics (age, weight, cause of death, donation after brain death [DBD] or after circulatory death and fWIT), graft characteristics (graft type, graft weight and graft-to-recipient weight ratio [GRWR]), preservation and operative data (CIT, HOPE duration, implantation warm ischemia and total preservation time) and postoperative outcomes.

The primary outcome was graft loss within 60 days after the index transplant, defined as retransplantation or death from any cause. Secondary outcomes were selected based on the benefits of HOPE previously reported in adult liver transplantation ^12–14,23^ and included:

− Early graft function: early allograft dysfunction, defined as Olthoff criteria ^24^; primary non-function, defined according to the Organ Procurement and Transplantation Network pediatric criteria as graft failure within 7 days of transplantation with at least two of the following: ALT ≥ 2000 U/L, INR ≥ 2.5, total bilirubin ≥ 10 mg/dL, or acidosis (arterial pH ≤ 7.30, venous pH ≤ 7.25 or lactate ≥ 4 mmol/L), resulting in retransplantation or death.
− Rejection: acute rejection and chronic rejection, confirmed by liver biopsy according to the Banff criteria ^25^.
− Vascular complications: hepatic artery thrombosis or stenosis, portal vein thrombosis or stenosis, and caval stenosis, diagnosed by Doppler ultrasound or CT angiography.
− Biliary complications: biliary leak, anastomotic and non-anastomotic biliary strictures, and ischemic cholangiopathy, diagnosed by ultrasound or cholangiography.
− Patient survival at time of the study.

### 2.4. Statistical analysis

Statistical analysis was performed using R version 4.5.3 (R Foundation for Statistical Computing, Vienna, Austria). The normality of data distribution was assessed using the Shapiro-Wilk test. Continuous variables are presented as median and interquartile range (IQR), while categorical variables are expressed as absolute frequencies and percentages. Continuous variables were compared using the Mann-Whitney U test. Categorical variables were analyzed with the Chi-square or Fisher’s exact test as appropriate.

To account for differences in baseline characteristics between groups, propensity score (PS) matching was performed using *MatchIt package*. The PS for receiving HOPE was estimated by logistic regression including recipient age, weight, retransplantation, graft type and type of donation (DBD/DCD), selected a priori as potential confounders. Patients were matched 1:1 using nearest-neighbor matching without replacement, with a caliper of 0.2 standard deviations of the logit of the PS. Covariate balance was assessed with standardized mean differences (SMD), considering an absolute SMD <0.1 as adequate balance. Odds ratios (OR) with 95% confidence intervals (CI) for graft loss were estimated in the matched cohort using Firth’s penalized logistic regression, to reduce small sample bias and account for rare events. Absolute risk differences with 95% CI were calculated using the Newcombe hybrid score method. After matching, covariates included in the propensity score model with a residual absolute SMD ≥ 0.1 were additionally adjusted for in the outcome model. Given the small number of events, no further covariates were added. To assess the robustness of the findings, the association between HOPE and graft loss was also evaluated in the overall cohort, both unadjusted and adjusted for the PS. Because some recipients contributed more than one transplant, a further sensitivity analysis was restricted to the first transplant per recipient during the study period.

In addition, a stratified analysis by type of donation was performed in the matched cohort, comparing HOPE versus static cold storage (SCS) separately in DBD and DCD grafts, as the effect of HOPE may differ according to donor type ^26^. Given the small number of DCD grafts, results in this stratum were reported descriptively. A two-sided p value < 0.05 was considered statistically significant.

## 3. RESULTS

### 3.1. Study population and baseline characteristics

A total of 148 liver transplants performed in 139 pediatric recipients were included: 55 (37%) with a HOPE-treated graft and 93 (63%) with a graft preserved by SCS alone. Eight recipients underwent more than one transplant during the study period (seven with two and one with three), accounting for nine retransplantations: six early retransplantations within 60 days after graft loss (five after loss of an SCS graft and one after loss of a HOPE-treated graft) and three late retransplantations (>60 days after the previous transplant), one of which used a HOPE-treated graft after a previous SCS transplant. Median follow-up was 37 (17-64) months overall, with shorter follow up in HOPE group (14 [6-22] vs 57 [39-73] months; *p < 0.001*). Baseline characteristics are shown in Table 1. Recipient age (*p = 0.8*), weight (*p = 0.5*), sex (*p = 0.9*), underlying disease (*p = 0.6*) and graft type (*p = 0.7*) were comparable between groups. HOPE grafts more frequently came from controlled DCD donors (18% vs 5.4%; *p = 0.013*) and the index transplant was less often a retransplantation in the HOPE group, although not significantly (9% vs 19%; *p = 0.1*). GRWR was lower in the HOPE group (*p = 0.049*). Compared with SCS, HOPE was associated with a shorter CIT but a longer total preservation time, with a median perfusion duration of 127 min (Table 1; Fig. 1).

**Figure 1.**
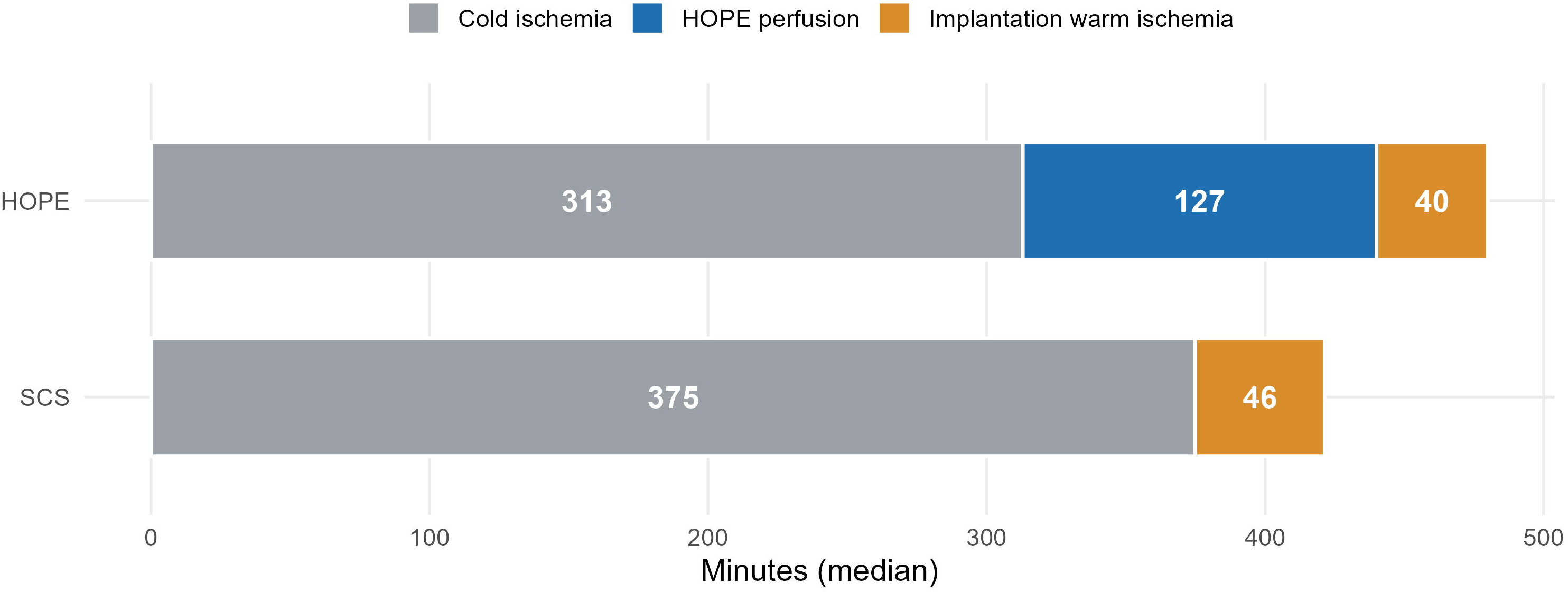
Graft preservation and implantation times in the HOPE and SCS groups.

**Table 1.**
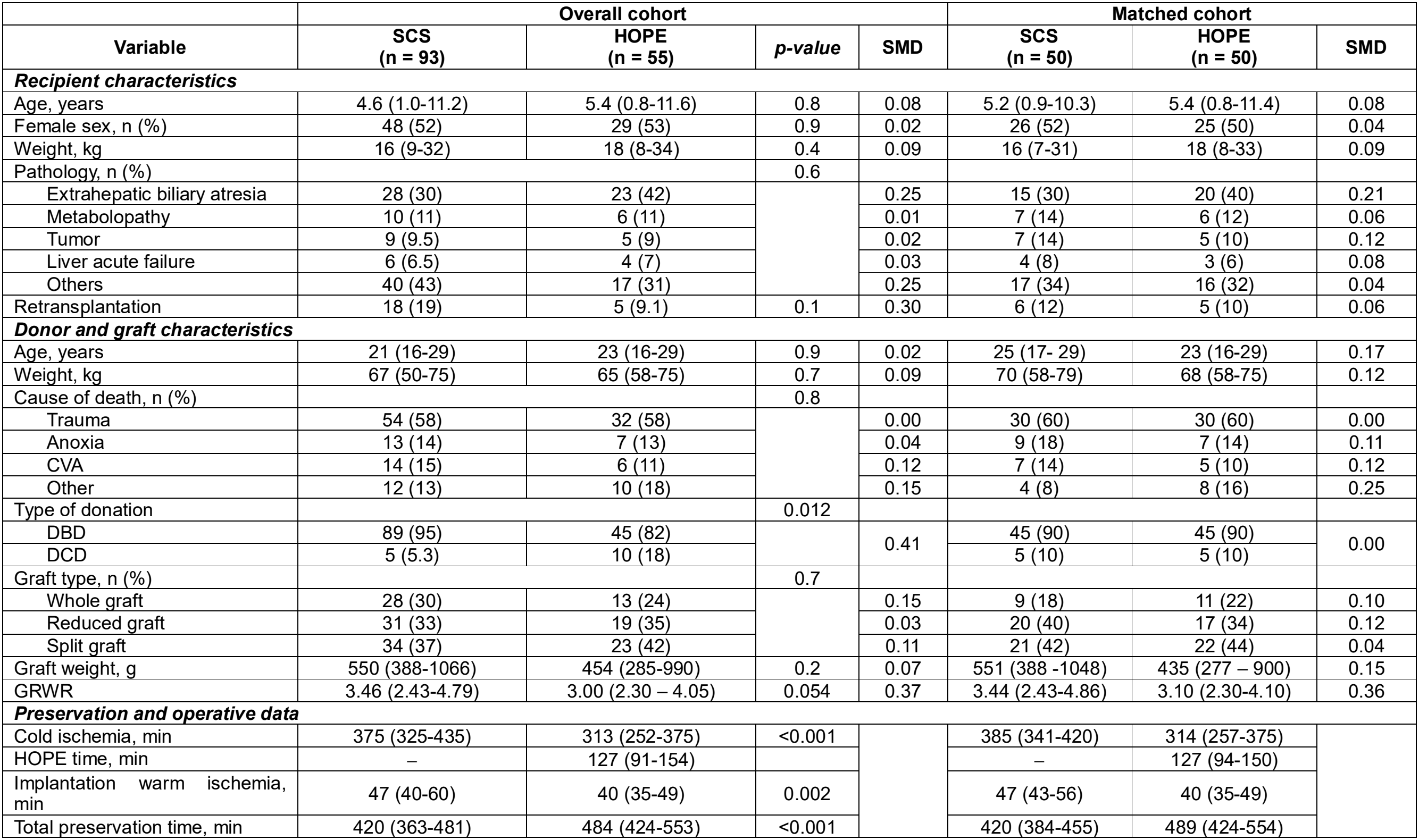
Recipient, graft and preservation characteristics in the overall and propensity score matched cohort.

|  | **Overall cohort** |  |  |  | **Matched cohort** |  |  |
| **Variable** | **SCS<br>(n = 93)** | **HOPE<br>(n = 55)** | ***p-value*** | **SMD** | **SCS<br>(n = 50)** | **HOPE<br>(n = 50)** | **SMD** |
|---|---|---|---|---|---|---|---|
| ***Recipient characteristics*** |  |  |  |  |  |  |  |
| Age, years | 4.6 (1.0-11.2) | 5.4 (0.8-11.6) | 0.8 | 0.08 | 5.2 (0.9-10.3) | 5.4 (0.8-11.4) | 0.08 |
| Female sex, n (%) | 48 (52) | 29 (53) | 0.9 | 0.02 | 26 (52) | 25 (50) | 0.04 |
| Weight, kg | 16 (9-32) | 18 (8-34) | 0.4 | 0.09 | 16 (7-31) | 18 (8-33) | 0.09 |
| Pathology, n (%) |  |  | 0.6 |  |  |  |  |
| Extrahepatic biliary atresia | 28 (30) | 23 (42) |  | 0.25 | 15 (30) | 20 (40) | 0.21 |
| Metabolopathy | 10 (11) | 6 (11) |  | 0.01 | 7 (14) | 6 (12) | 0.06 |
| Tumor | 9 (9.5) | 5 (9) |  | 0.02 | 7 (14) | 5 (10) | 0.12 |
| Liver acute failure | 6 (6.5) | 4 (7) |  | 0.03 | 4 (8) | 3 (6) | 0.08 |
| Others | 40 (43) | 17 (31) |  | 0.25 | 17 (34) | 16 (32) | 0.04 |
| Retransplantation | 18 (19) | 5 (9.1) | 0.1 | 0.30 | 6 (12) | 5 (10) | 0.06 |
| ***Donor and graft characteristics*** |  |  |  |  |  |  |  |
| Age, years | 21 (16-29) | 23 (16-29) | 0.9 | 0.02 | 25 (17- 29) | 23 (16-29) | 0.17 |
| Weight, kg | 67 (50-75) | 65 (58-75) | 0.7 | 0.09 | 70 (58-79) | 68 (58-75) | 0.12 |
| Cause of death, n (%) |  |  | 0.8 |  |  |  |  |
| Trauma | 54 (58) | 32 (58) |  | 0.00 | 30 (60) | 30 (60) | 0.00 |
| Anoxia | 13 (14) | 7 (13) |  | 0.04 | 9 (18) | 7 (14) | 0.11 |
| CVA | 14 (15) | 6 (11) |  | 0.12 | 7 (14) | 5 (10) | 0.12 |
| Other | 12 (13) | 10 (18) |  | 0.15 | 4 (8) | 8 (16) | 0.25 |
| Type of donation |  |  | 0.012 |  |  |  |  |
| DBD | 89 (95) | 45 (82) |  | 0.41 | 45 (90) | 45 (90) | 0.00 |
| DCD | 5 (5.3) | 10 (18) |  |  | 5 (10) | 5 (10) |  |
| Graft type, n (%) |  |  | 0.7 |  |  |  |  |
| Whole graft | 28 (30) | 13 (24) |  | 0.15 | 9 (18) | 11 (22) | 0.10 |
| Reduced graft | 31 (33) | 19 (35) |  | 0.03 | 20 (40) | 17 (34) | 0.12 |
| Split graft | 34 (37) | 23 (42) |  | 0.11 | 21 (42) | 22 (44) | 0.04 |
| Graft weight, g | 550 (388-1066) | 454 (285-990) | 0.2 | 0.07 | 551 (388 -1048) | 435 (277 – 900) | 0.15 |
| GRWR | 3.46 (2.43-4.79) | 3.00 (2.30 – 4.05) | 0.054 | 0.37 | 3.44 (2.43-4.86) | 3.10 (2.30-4.10) | 0.36 |
| ***Preservation and operative data*** |  |  |  |  |  |  |  |
| Cold ischemia, min | 375 (325-435) | 313 (252-375) | <0.001 |  | 385 (341-420) | 314 (257-375) |  |
| HOPE time, min | – | 127 (91-154) |  |  | – | 127 (94-150) |  |
| Implantation warm ischemia, min | 47 (40-60) | 40 (35-49) | 0.002 |  | 47 (43-56) | 40 (35-49) |  |
| Total preservation time, min | 420 (363-481) | 484 (424-553) | <0.001 |  | 420 (384-455) | 489 (424-554) |  |

### 3.2. Propensity score matching

Before matching, the largest imbalances between groups were observed for retransplantation (SMD 0.30) and type of donation (SMD 0.41), with smaller differences in whole-graft use (SMD 0.15) (Table 1). After propensity score matching, 50 HOPE transplant (49 recipients) were matched to 50 SCS transplants (48 recipients). Three recipients (one HOPE and two SCS) contributed two transplants each within the same group, owing to early retransplantation after graft loss.

Five HOPE transplants remained unmatched, all with grafts from controlled DCD donors, as the number of DCD grafts in the SCS group was insufficient to provide suitable matches; 43 SCS recipients were also excluded from the matched cohort. In the matched cohort, the proportion of DCD grafts (10% vs. 10%) and retransplantation (10% vs. 12%) were similar between groups, and all covariates included in the propensity score model were balanced (absolute SMD < 0.1), except graft type (whole graft, SMD 0.10; reduced-size graft, SMD 0.12), which was therefore included in the outcome model (Figure 2). Some residual imbalance persisted in variables not included in the propensity score, with absolute SMD ≤ 0.25 for all except GRWR (SMD 0.36) (Table 1).

**Figure 2.**
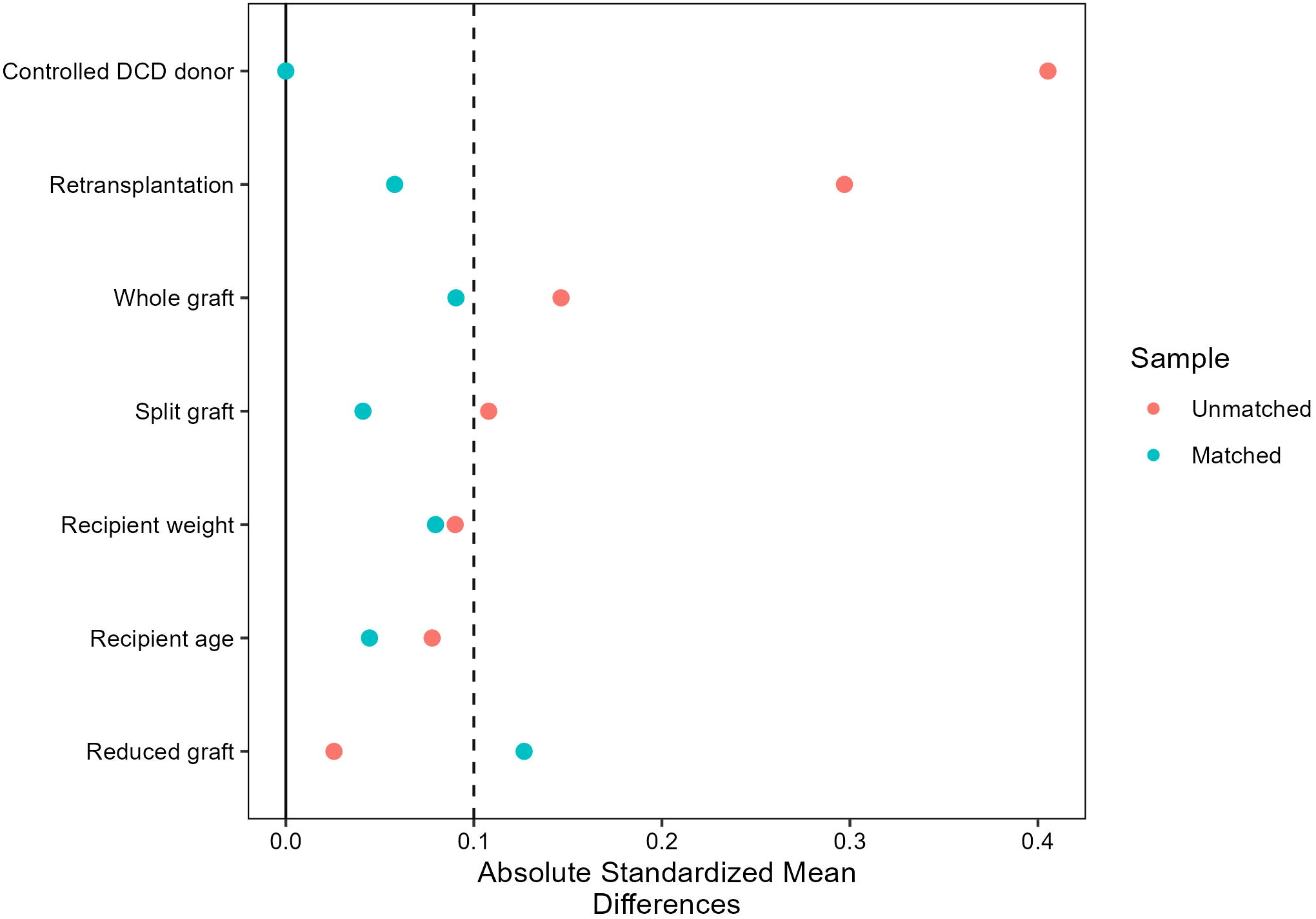
Covariate balance before and after propensity score matching. Absolute standardized mean differences (SMD) of the covariates included in the propensity score model in the overall (unmatched) and matched cohorts. The dashed vertical line indicates the threshold of 0.1, below which covariates were considered balanced.

### 3.3. Primary outcome

In the matched cohort, graft loss occurred in 2/50 (4.0%) HOPE transplants and 7/50 (14.0%) SCS transplants (unadjusted absolute risk difference, −10.0 percentage points; 95% CI −22.5 to 1.8). In the primary analysis (Firth penalized logistic regression adjusted for graft type), HOPE was associated with lower odds of graft loss, although the confidence interval included unity (OR 0.29, 95% CI 0.05−1.16; *p = 0.08*); the unadjusted estimate was similar (OR 0.29, 95% CI 0.05−1.19; *p = 0.08*). PNF accounted for 3 of the 7 graft losses in the SCS group; the remaining losses were due to hepatic artery thrombosis, refractory acute rejection, septic shock and acute respiratory distress syndrome, whereas both graft losses in the HOPE group were due to PNF (Table 2).

**Table 2.** Characteristics and causes of graft loss within 60 days in the propensity score-matched cohort.

| **Case** | **Group** | **Type of donation** | **Type of graft** | **Cause of graft loss** | **Day of graft loss** | **Outcome** |
|---|---|---|---|---|---|---|
| **1** | SCS | DBD | Split | Septic shock | 16 | Deceased |
| **2** | SCS | DCD | Whole | Primary non-function | 4 | Deceased |
| **3** | SCS | DBD | Reduced | Acute respiratory distress syndrome | 52 | Deceased |
| **4** | SCS | DCD | Whole | Refractory acute rejection | 59 | Deceased |
| **5** | SCS | DBD | Whole | Arterial thrombosis | 3 | Retransplant |
| **6** | SCS | DBD | Split | Primary non-function | 4 | Retransplant |
| **7** | SCS | DCD | Reduced | Primary non-function | 2 | Retransplant |
| **8** | HOPE | DBD | Reduced | Primary non-function | 2 | Retransplant |
| **9** | HOPE | DBD | Split | Primary non-function | 1 | Deceased |

### 3.4. Sensitivity analysis

In the overall cohort, graft loss occurred in 2/55 (3.6%) HOPE and 10/93 (10.8%) SCS transplants. Point estimates were in the same direction as in the matched analysis, with confidence intervals including unity, both unadjusted (OR 0.37, 95% CI 0.07−1.35; *p = 0.14*) and after adjustment for the propensity score (OR 0.28, 95% CI 0.06−1.20; *p = 0.09*) (Figure 3).

**Figure 3.**
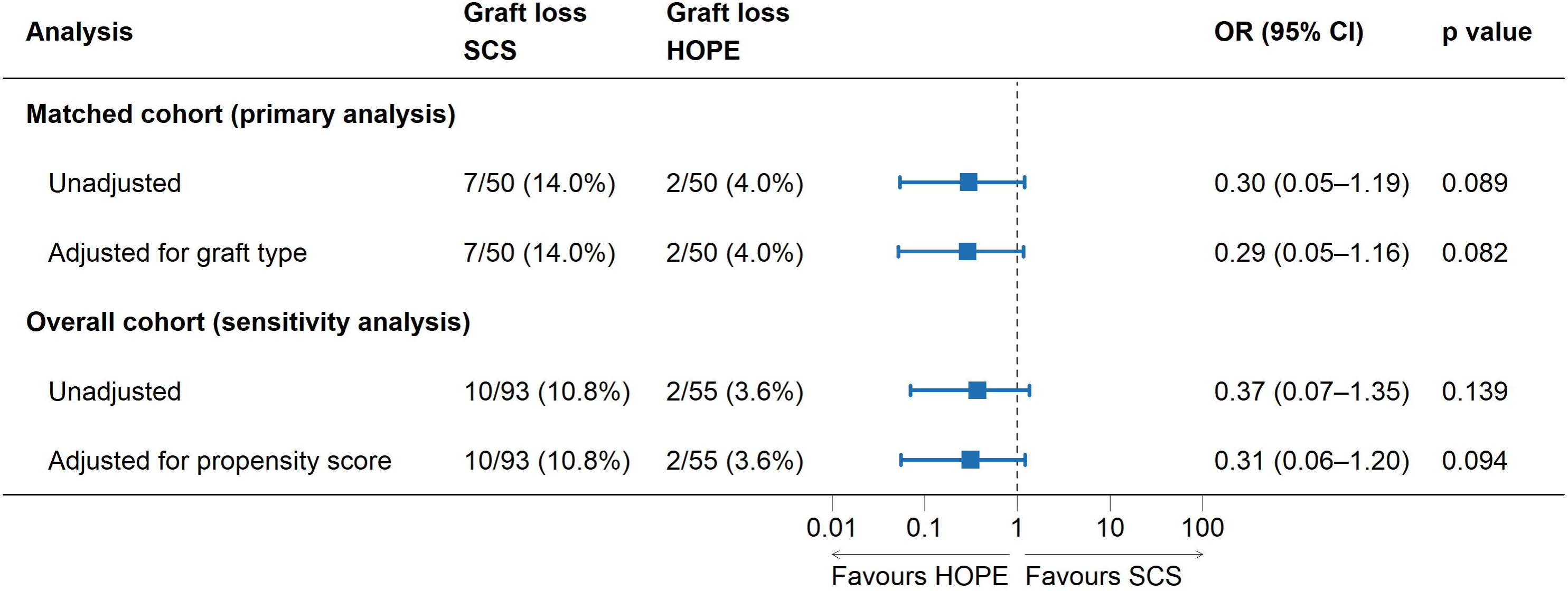
Association between HOPE and graft loss in the matched and overall cohorts. Forest plot showing odds ratios (OR) with 95% confidence intervals (CI) for graft loss in HOPE versus SCS recipients, estimated by Firth’s penalized logistic regression.

When the analysis was restricted to the first transplant per recipient (139 transplants; 53 HOPE and 86 SCS), graft loss occurred in 2 (3.8%) and 9 (10.5%) transplants, respectively, and the PS-adjusted OR was 0.32 (95% CI 0.05–1.26; *p = 0.11*).

### 3.5. Secondary outcomes

Secondary outcomes in the matched cohort are summarized in Table 3. HOPE grafts had lower peak AST (1457 vs 2395 IU/L; *p = 0.007*) and ALT levels (995 vs 1560 IU/L; *p = 0.015*) and EAD was less frequent (38% vs 62%; *p = 0.016*). Biliary leak was numerically more frequent after HOPE (14% vs 6%; *p = 0.2*), whereas anastomotic biliary strictures occurred only after SCS (0% vs 10%; *p = 0.056*). Rates of PNF, rejection and vascular complications did not differ significantly between groups (Figure 4). At the end of follow-up, patient survival was 93.9% (46/49 recipients) in the HOPE group and 91.7% (44/48) in the SCS group.

**Figure 4.**
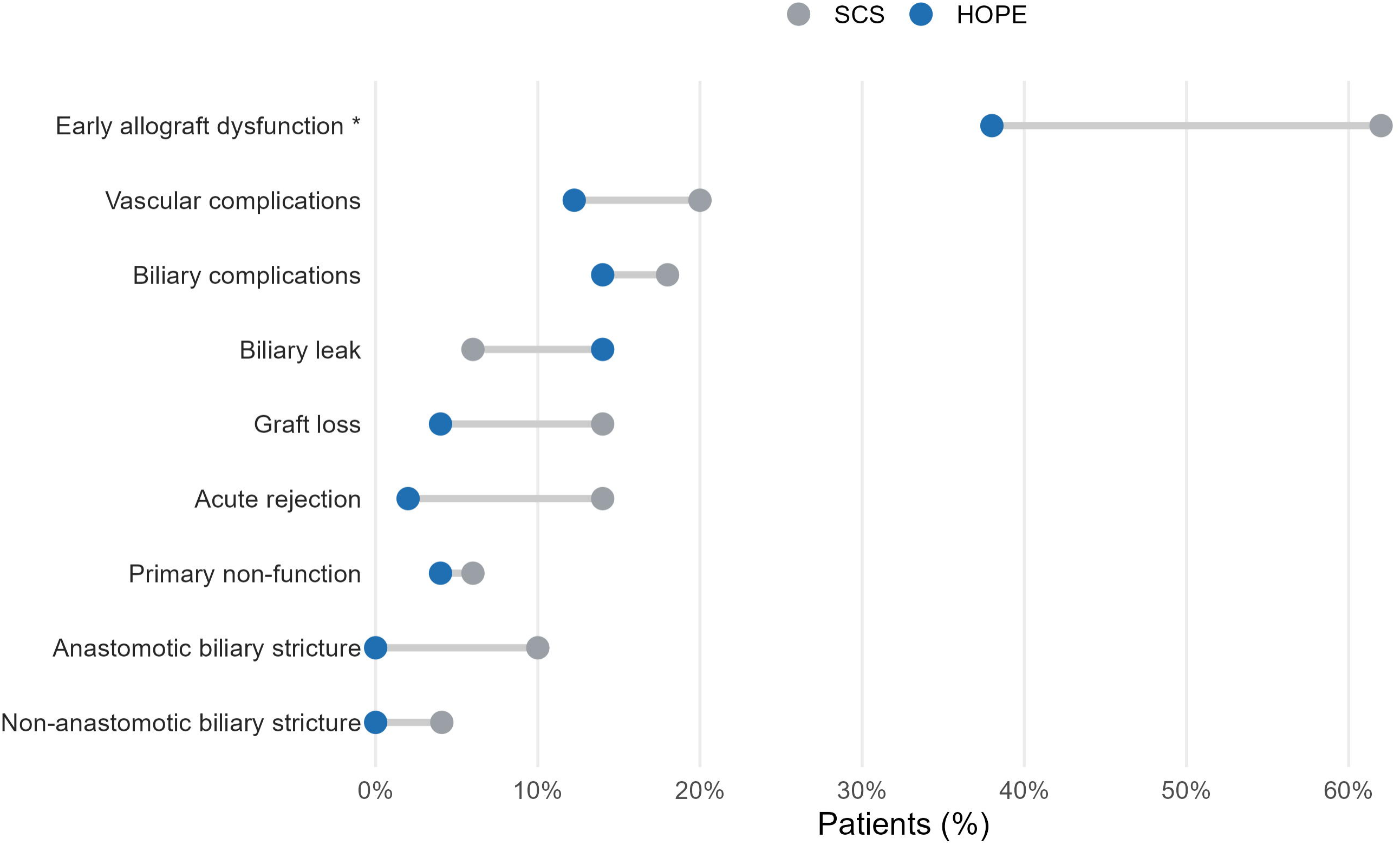
Postoperative outcomes in the propensity score-matched cohort. Proportion of patients presenting each outcome in the HOPE and SCS groups (n = 50 each). Dots represent the percentage in each group and lines connect both groups for each outcome. * p < 0.05.

**Table 3.** Postoperative outcomes in the propensity score-matched cohort.

|  | **Matched cohort** |  |  |
| **Outcome** | **SCS<br>(n = 50)** | **HOPE<br>(n = 50)** | **p value** |
|---|---|---|---|
| ***Primary outcome*** |  |  |  |
| Graft loss, n (%) | 7 (14) | 2 (4) | 0.2 |
| ***Early graft function*** |  |  |  |
| Peak AST | 2395 (1376-3233) | 1457 (945-2510) | 0.007 |
| Peak ALT | 1560 (931 – 2404) | 995 (635 – 1677) | 0.015 |
| EAD, n (%) | 31 (62) | 19 (38) | 0.016 |
| PNF, n (%) | 3 (6) | 2 (4) | 0.9 |
| ***Rejection, n (%)*** |  |  |  |
| Acute rejection | 7 (14) | 1 (2) | 0.059 |
| Chronic rejection | 0 (0) | 0 (0) | - |
| ***Vascular complications, n (%)*** |  |  |  |
| Any vascular complication | 10 (20) | 6 (12) | 0.3 |
| Hepatic artery thrombosis | 3 (6) | 3 (6) | 0.9 |
| Portal vein thrombosis | 2 (4) | 1 (2) | 0.9 |
| Hepatic artery stenosis | 0 (0) | 0 (0) | - |
| Portal vein stenosis | 5 (10) | 2 (4) | 0.4 |
| Caval stenosis | 0 (0) | 2 (4) | 0.5 |
| ***Biliary complications, n (%)*** |  |  |  |
| Biliary leak | 3 (6) | 7 (14) | 0.2 |
| Anastomotic stricture | 5 (10) | 0 (0) | 0.056 |
| Non-anastomotic stricture | 2 (4) | 0 (0) | 0.2 |
| Ischemic cholangiopathy | 0 (0) | 0 (0) | - |

### 3.6. Stratified analysis by type of donation

Results of the stratified analysis are shown in Table 4. Within the matched cohort, covariate balance was acceptable among DBD grafts (all absolute SMD < 0.15), whereas residual imbalances persisted among the 10 DCD grafts. Among matched DBD transplants, graft loss occurred in 2/45 (4%) HOPE and 4/45 (9%) SCS transplants (*p = 0.68*). In this stratum, HOPE was associated with lower peak AST (*p = 0.003*) and ALT (*p = 0.012*), and with less frequent EAD (36% vs. 64%; *p = 0.006*).

**Table 4.**
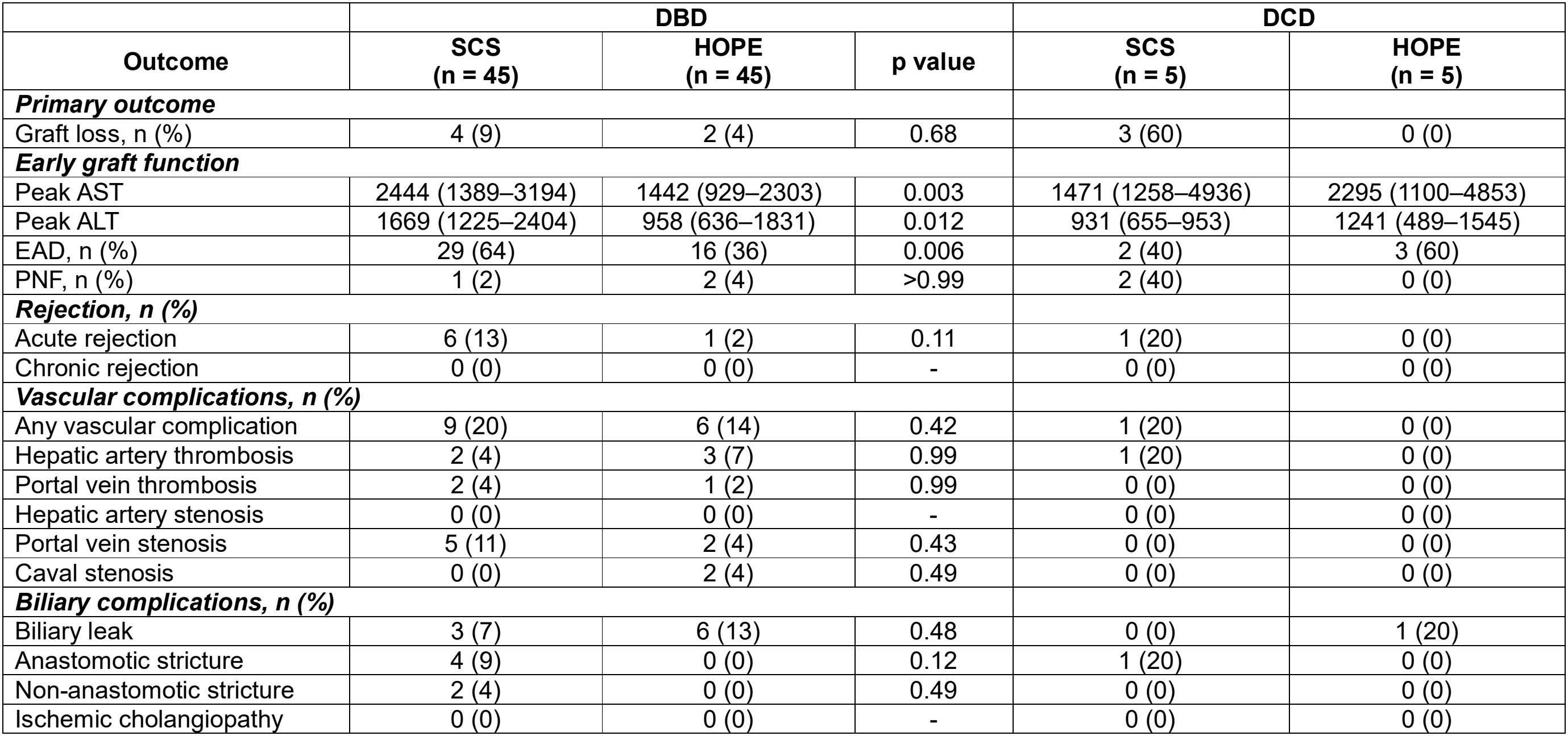
Postoperative outcomes stratified by type of donation in the propensity score-matched cohort.

Among matched controlled DCD transplants, median fWIT was 21 (19-34) minutes in the HOPE group and 24 (20-27) min in the SCS group, and median NRP duration was 102 (87-104) and 85 (80-93) minutes, respectively. Graft loss occurred in none of the 5 HOPE and in 3 of the 5 SCS transplants, 2 of which were due to primary non-function, whereas EAD was observed in 3 HOPE and 2 SCS transplants. None of the 5 unmatched HOPE-treated DCD transplants experienced graft loss.

## 4. DISCUSSION

In this single-center propensity score-matched study of pediatric liver transplants, 60-day graft loss occurred in 4.0% of transplants after HOPE and 14.0% after SCS (OR 0.29, 95% CI 0.05–1.16). This difference was not statistically significant, and the estimate was imprecise owing to the small number of events. In exploratory secondary analyses, HOPE was associated with lower peak transaminase levels and a lower incidence of EAD, a finding that was also observed among recipients of DBD grafts. Taken together, these findings do not establish an effect of HOPE on graft survival, but suggest a potential benefit on early graft injury that should be considered hypothesis-generating.

### 4.1. Graft loss at 60 days

The effect of HOPE on 60-day graft loss in this cohort remains uncertain. Graft loss at 60 days was numerically lower with HOPE (4% vs 14%; risk difference − 10%, 95% CI −22.5% to 1.8%), but the confidence interval was compatible with a substantial reduction, no difference or a small increase and the sensitivity analyses relied largely on the same observations, so they do not provide independent confirmation. The direction is the same as in adult meta-analyses including nonrandomized studies, which reported lower 1-year graft loss with HOPE without a significant reduction in PNF ^26,27^, whereas meta-analyses restricted to randomized trial are mixed ^11–13^. Those 1-year estimates may include later events, such as ischemic biliary complications, which typically lead to retransplantation within 3-6 months ^28^.

Our 60-day window captures a different set of events. PNF, the complication most directly related to preservations differed little between arms and the remaining 4 SCS graft losses were isolated events with other causes. With these single events, this analysis is descriptive and therefore cannot distinguish an effect on HOPE from chance or technical factor.

Previous pediatric comparisons of HOPE included 15 and 22 HOPE treated recipients, mostly with split or reduced graft, and found no significant difference in 1-year graft survival ^17,18^. With few events in their control groups, they had limited power to detect a difference, so their results do not exclude an effect. To our knowledge, our cohort is the largest comparative pediatric series of HOPE reported to date, and graft loss after SCS was higher than in previous series, which may partly explain why our estimate favors HOPE, although case mix, definitions of graft loss, and era may also contribute and our interval remains compatible with no difference.

Donor type is a further source of variations. DCD grafts are rarely used in children so adult data are the main reference. In our matched cohort, DCD grafts were few but graft loss occurred in 3 of 5 after SCS and none after HOPE. Adult data suggest a larger effect of HOPE in DCD than in DBD extended-criteria grafts (RR 0.38, 95% CI 0.20-0.73) ^26^. Our findings go in the same directions, but five pairs cannot support conclusions on effect modifications.

### 4.2. Early graft injury

Early graft injury was lower after HOPE in exploratory, unadjusted analyses, with less EAD (38% vs 62%) and lower peak AST and ALT. This agrees with adult randomized trials ^14–16,23^ and meta-analyses of randomized trials ^12,13^ and with a pediatric split graft series showing less post-reperfusion syndrome and lower histologic ischemia–reperfusion injury after HOPE than after SCS ^17^. Mitochondrial protection during oxygenated hypothermic perfusion, through succinate metabolism and ATP replenishment before reperfusion, has been proposed as a mechanism ^9^. Whether less EAD yields clinical benefit in adults remains uncertain. One-year graft survival was similar in a recent multicenter trial (95.4% vs 92.7%) ^14^, and a French trial found little clinical impact on morbidity or survival despite less EAD ^23^, although meta-analyses of randomized trials report fewer biliary complications with HOPE ^12,13^ and, in the most recent, fewer retransplantations despite comparable 1-year graft survival ^12^. In our cohort, PNF was infrequent and similar between arms (2 vs 3 events), so we cannot determine whether the lower EAD reflects milder injury or a difference in graft failure. EAD was frequent in both arms, above pooled rates in adult randomized trials (17.8% with HOPE and 33.5% with SCS) ^12^. This may be explained in part by graft type, as 80% of grafts were reduced or split (82% with SCS and 78% with HOPE), and graft reduction or splitting could contribute to higher transaminase levels, which are components of the Olthoff definition. In addition, these criteria, validated in adults ^24^, have been reported to perform poorly in children ^10^. Because EAD is defined partly by peak transaminase levels, these findings are not independent and should be read as a single signal.

### 4.3. Secondary clinical outcomes

Secondary outcomes were exploratory and based on few events, with no clear differences observed between groups. Moreover, because follow-up was shorter after HOPE (14 vs 57 months), late events may have gone undetected.

Acute rejection was numerically less frequent after HOPE (2% vs 14%; *p = 0.059*), though the estimate remains imprecise. Notably, an adult meta-analysis found a similar protective trend for HOPE (odds ratio 0.54, 95% CI 0.29–1.00) ^29^, potentially mediated by reduced ischemia–reperfusion-associated innate immune activation ^9^, although changes in immunosuppression protocols over time may also have contributed.

Biliary findings, by contrast, pointed in opposing directions. While anastomotic strictures occurred exclusively in the SCS group (0% vs 10%; *p = 0.056*), randomized trials in adults associate HOPE with fewer nonanastomotic, rather than anastomotic strictures ^30^, as the latter may depend more heavily on surgical factors, era, and duration of follow-up. In our cohort, nonanastomotic strictures were rare, whereas biliary leaks were more frequent after HOPE (14% vs 6%), possibly reflecting technical challenges inherent to reduced and split grafts.

Finally, vascular complications were comparable across groups, including hepatic artery thrombosis (6% in both arms), which aligns with an adult meta-analysis showing no significant reduction in this complication with HOPE (RR 0.59, 95% CI 0.26–1.34) ^26^.

### 4.4. Limitations

Our study has several limitations. First, given its single-center, nonrandomized design, residual confounding by unmeasured factors cannot be excluded despite propensity score matching. Second, because HOPE was implemented more recently, temporal changes in clinical practice may have influenced outcomes, while shorter follow-up in the HOPE group limits the assessment of late complications. Third, the small sample size and low event rates reduced statistical precision and precluded subgroup analyses by graft or donor type; consequently, secondary outcomes should be interpreted as exploratory.

In addition, propensity score matching further reduced the analytical cohort, which may limit generalizability to the unmatched population as well as to other centers or HOPE protocols. Furthermore, using the transplant as the unit of analysis meant that some recipients contributed more than one observation, although a sensitivity analysis restricted to first transplants yielded consistent findings. Finally, the Olthoff criteria for EAD were developed and validated in adults and may not be fully applicable to pediatric recipients. Larger, multicenter prospective studies are needed to establish the effect of HOPE on graft survival in children.

## 5. Conclusions

In this single-center, propensity score-matched cohort of pediatric liver transplant recipients, HOPE was associated with numerically lower 60-day graft loss, but the confidence interval remained compatible with a substantial reduction, no difference, or a small increase. Markers of early graft injury were generally lower after HOPE in exploratory analyses, whereas other secondary outcomes did not differ consistently between groups. These findings remain hypothesis-generating and warrant confirmation in larger, multicenter prospective studies.

## AUTHORSHIP PAGE

Conceptualization, V.M, A.AM and H.F.; Methodology, V.M, ML.L., A.AM, V.I and H.F.; Software, ML.L; Validation, V.M., ML.L., A.AM. and H.F.; Formal Analysis, ML.L.; Investigation, V.M, ML.L., A.AM, V.I, Q.MJ, F.E and H.F.; Resources, V.M, ML.L., A.AM, V.I, Q.MJ, F.E and H.F.,; Data Curation, V.M and ML.L.; Writing – Original Draft Preparation, V.M and ML.L.; Writing – Review & Editing, A.AM, V.I, Q.MJ, F.E and H.F.; Visualization A.AM and H.F.; Supervision, A.AM. and H.F.

## DISCLOSURE

Francisco Hernández is an advisor for Bridge to Life and receives payment for this role; the relationship is ongoing. The remaining authors declare no conflicts of interest.

## Declaration of generative AI and AI-assisted technologies in the manuscript preparation process

During the preparation of this work, the author(s) used Claude (Anthropic) in order to check and correct the grammar and language of the manuscript. After using this tool/service, the author(s) reviewed and edited the content as needed and take(s) full responsibility for the content of the published article.

## Data Availability

All data produced in the present study are available upon reasonable request to the authors

## ABBREVIATIONS PAGE

ALT: alanine aminotransferase
AST: aspartate aminotransferase
ATP: adenosine triphosphate
CI: confidence interval
CIT: cold ischemia time
CT: computed tomography
DBD: donation after brain death
DCD: donation after circulatory death
EAD: early allograft dysfunction
fWIT: functional donor warm ischemia time
GRWR: graft-to-recipient weight ratio
HOPE: hypothermic oxygenated machine perfusion
INR: international normalized ratio
IQR: interquartile range
IRI: ischemia-reperfusion injury
LT: liver transplantations
NRP: normothermic regional perfusion
OR: odds ratio
PaO: perfusate oxygen partial pressure
PNF: primary graft non-function
PS: propensity score
RR: risk ratio
SCS: static cold storage
SMD: standardized mean difference

